# A comparative evaluation of explainable artificial intelligence methods applied to amyloid-PET positivity classification

**DOI:** 10.64898/2026.12.11.26369276

**Authors:** Sophie A. Martin, Lyduine E. Collij, Leonard Pieperhoff, Alle Meije Wink, Emma S. Luckett, Ariane Bollack, David Vállez-García, Frederik Barkhof, James H. Cole, the AMYPAD consortium

**Affiliations:** UCL Hawkes Institute, UCL, London, WC1V 9LB, UK; Department of Radiology and Nuclear Medicine, Amsterdam UMC location VUmc, Amsterdam, the Netherlands; Amsterdam Neuroscience, Brain Imaging, Amsterdam, the Netherlands; GE HealthCare, Chalfont St Giles, Buckinghamshire, HP8 4SP, UK; Department of Medical Physics and Biomedical Engineering, University College London, WC1V 9LB, UK; Barcelonaβeta Brain Research Center, Pasqual Maragall Foundation, 08005 Barcelona, Spain; Centro de Investigación Biomédica en Red Bioingeniería, Biomateriales y Nanomedicina (CIBER-BBN), Instituto de Salud Carlos III, Madrid, Spain; Queen Square Institute of Neurology, University College London, WC1V 9LB, UK

**Keywords:** amyloid PET, neuroimaging, artificial intelligence, explainable artificial intelligence

## Abstract

**Purpose:** Positron emission tomography (PET) imaging can be used to detect amyloid plaques, an early-stage indicator of Alzheimer’s disease (AD). Recent studies have explored the use of artificial intelligence (AI) for automated amyloid PET classification but explaining model predictions remains challenging. Despite the availability of explainable AI (XAI) methods, it is often unclear whether their explanations highlight biologically relevant imaging features. This study compared ten XAI methods by evaluating how well their explanations reflect regional amyloid burden and model behaviour.

**Methods:** A 3D convolutional neural network was trained to classify amyloid-positive individuals using static PET scans from the AMYPAD PNHS cohort (n=1316). Beyond predictive accuracy, this setting provides a unique opportunity to assess whether model attributions reflect an individual’s spatial distribution of amyloid burden. Saliency maps were quantitively evaluated by correlating regional saliency intensities with regional amyloid SUVR values at the individual-level and by assessing their agreement with model sensitivity.

**Results:** The model achieved an area-under-the-receiver-operator curve of 97.5% [95% confidence interval: 95.6-98.9%], with robust performance across two different tracers. Among the evaluated methods, Guided Grad-CAM showed the strongest combination of quantitative performance and anatomically specific visualisations, with high correspondence in regions associated with early amyloid accumulation. Conclusions: These findings demonstrate that biologically grounded evaluation can provide objective measures of explanation quality beyond visual inspection alone, supporting the development of more interpretable AI tools for amyloid PET classification.

## 1. Introduction

Amyloid imaging can be used to identify the hallmarks of neurodegenerative diseases such as Alzheimer’s disease (AD), before symptom onset. Identifying individuals with abnormal levels of amyloid serves as a critical marker of AD risk [1]. Whilst current methods for defining amyloid positivity rely on visual assessment or pre-defined thresholds, developments in artificial intelligence also offer an opportunity to automate this process, reducing subjectivity and potentially aiding to differentiate equivocal cases [2], [3], [4]. However, many applications of artificial intelligence (AI) are critiqued due to the opaque nature of their decision-making processes, posing a challenge to the translation of AI tools in clinical pipelines. Explainable artificial intelligence (XAI) describes a range of techniques that aim to shed light on a model’s reasoning process. Their mechanisms vary from systematically probing models to exploiting learned parameters. Ultimately, the goal of model explanations is context- and application-specific. In some cases, model explanations may serve to aid in model design and debugging, by exposing potentially unwanted bias and allowing developers to encourage models to focus on more meaningful features. From a clinical perspective, explanations can aid transparency, allowing healthcare professionals to interpret, communicate and justify the outputs of an AI-based decision-making tool [5], [6], [7], [8], [9]. However, a critical challenge lies in validating the quality of model explanations. Across the broader computer vision domain, several frameworks and metrics have been proposed to quantify the quality of model explanations in reference to a ground truth. For example, the Co-12 framework describes 12 desirable properties of a model explanations, to capture qualities such as faithfulness to the decision-making process and robustness to perturbations of the input data [10]. Whilst this offers a way of consistently comparing explanations, they can fail to account for nuances that arise in certain domains. For example, unlike natural images, medical images do not always contain clearly distinguishable features. Occurrences of pathology do not always have clear observable boundaries that can be segmented and annotated. Additionally, in many cases, defining a ground truth explanation is non-trivial. For example, the highly heterogenous nature of AD, means that neuroanatomical patterns differ greatly between individuals with pathological signatures that are often differentially localised across the brain [11], [12], [13], [14]. Moreover, in a medical context, it may be important to consider the biological significance of salient regions, motivating the design of context-aware validation frameworks.

In this study, we trained a deep learning (DL) model on the task of amyloid positivity classification using a cohort of mostly cognitively normal individuals from The Amyloid Imaging to Prevent Alzheimer’s Disease Prognostic and Natural History Study (AMYPAD PNHS) [15], [16] and present a quantitative evaluation framework that supports individual-level validation. At the time of writing, very few studies have applied and combined, amyloid-positron emission tomography (PET) imaging, deep learning and XAI validation. However, amyloid positivity classification provides an opportunity to explore the alignment between model explanations with amyloid burden. The primary aim was therefore not developing the best classifier but establishing a quantitative approach for validating explainability methods in amyloid PET analyses.

Within the Co-12 framework, alignment is presented as how well the explanation corresponds with existing domain knowledge [10]. This can be difficult to determine, particularly for ‘black-box’ models such as neural networks. However, in this study, a biologically grounded measure of alignment can be obtained by comparing model explanations against measures of regional amyloid uptake. Another important metric is fidelity, which measures how well an explanation reflects the behaviour of the underlying model [17]. In dementia neuroimaging, alignment is commonly assessed using group-level disease patterns or regions of interest derived from prior meta-analyses [18], [19], rather than individual-level measures. Previous efforts to validate the fidelity of model explanations have also relied on synthetic datasets containing controlled sources of bias or artificially generated imaging features [20]. However, these approaches are often limited to the detection of localised features such as brain lesions and cannot readily validate diffuse patterns across the image for individual participants.

### 1.1. Related Work

Son et al. compared several DL models on 2D amyloid-PET images (florbetapir (FBP) tracer) with an 83% agreement with classification based on standardised uptake value ratio (SUVR) thresholds [21]. More recently, Fan et al. introduced the AmyPETNet model [2], which was trained on 1528 3D PET images (using FBP tracer only) and evaluated on data from five different cohorts and five different tracers (FBP, flutemetamol (FMT), florbetaben (FBB), flutafuranol (NAV4964), Pittsburgh Compound B (PiB)). This model achieved balanced accuracies between 92.1% and 97.5% across the test cohorts and good robustness to different tracers, demonstrating that high predictive accuracy can be obtained using a relatively small training sample. Additionally, local interpretable model-agnostic explanations (LIME) were applied to generate group-averaged saliency maps. Fan et al. reported high saliency in the cerebrum, a region where early amyloid beta deposition occurs and found that the model was able to delineate white matter boundaries [2]. Although they were able to include model explanations for different tracers, they did not quantitatively assess the agreement between regional SUVR values and model saliency. This is likely to be due to the limitations of LIME, which tend to produce coarser maps rather than voxel-level explanations. These factors motivated the comparison of multiple XAI methods in this study, particularly those that differ in the granularity of their attribution maps, which may influence the interpretation of model explanations. Furthermore, we sought to move beyond group-averaged model explanations, as previous studies have largely restricted their analyses to amyloid-positive versus amyloid-negative groups. Another key distinction lies in the choice of label. The study by Fan et al. applied standardised cut-off values for the respective tracers, whereas here, scans were labelled as positive based on visual assessment from trained radiologists. Whilst both approaches have limitations, using visual reads as ground truth labels instead of predefined thresholds means that the model is trained under conditions closer to clinical interpretation.

Across broader applications of AI, there have been an increasing number of efforts to devise frameworks to validate and assess the quality of model explanations. For example, Miro-Nicolau et al. designed a custom dataset with ground truth explanations and applied 13 XAI techniques to explain the predictions of a CNN [17]. Based on the agreement between the explanations and pre-defined reference, the authors concluded that methods based on backpropagation were more accurate and reliable than class activation mapping (CAM)- and perturbation-based methods. Similarly, several groups have conducted a set of quality checks to probe the robustness of model explanations [22], [23]. Adebayo et al. found that many methods failed these checks in the context of natural image classification, prompting researchers to go beyond visual assessment [22]. However, most of these studies have focused on natural images and non-medical tasks. Methods that fail strict quality criteria may still offer utility for addressing clinical challenges and there remains a gap in the literature for context-aware assessments of XAI. Medical imaging tasks also present unique challenges such as the high dimensionality of imaging data, and subtly of disease patterns. Nonetheless, research into XAI is growing across dementia and neuroimaging applications [20], [24], [25]. Siegel et al. compared a suite of XAI methods using a large dataset of magnetic resonance imaging (MRI) scans and various prediction tasks [24]. The authors found methods such as layer-wise relevance propagation (LRP) to lead to a high number of false positive artifacts and Grad-CAM to fall short in terms of localisation. Guo et al. applied XAI to MRI-based brain age prediction and found that integrated gradients (IG)-based explanations where most neuroanatomically insightful, corroborating the findings of Wang et al. [26]. In dementia research, evaluating XAI outputs is particularly challenging, driven partly by the difficulty in obtaining ground-truth explanations and ongoing research into disease mechanisms. Nonetheless, Leondardsen et al. applied the LRP method to explain MRI-based dementia prediction and highlighted how LRP derived saliency can generate spatially rich explanations that align with existing knowledge and can also complement downstream tasks [19].

By combining deep learning and XAI to the task of amyloid positivity classification, this study explores the alignment and fidelity of visual model explanations based on quantifiable measures of amyloid burden. Additionally, we explore whether AI could support inter-rater disagreement for cases that were difficult to label visually. Explaining model predictions will be key for integrating AI into clinical decision-making, with potential applications in trial stratification or screening.

## 2. Materials and Methods

### 2.1. Dataset

Data were collected from the AMYPAD PNHS (AMYPAD PNHS is registered at www.clinicaltrialsregister.eu with the EudraCT Number: 2018-002277), a multicentre European study designed to evaluate the value of quantitative amyloid-PET biomarkers in pre-dementia populations, with participants recruited between October 2018 and July 2022 [15], [16]. Details on the AMYPAD PNHS study design, parent cohorts and participant recruitment are described by Alves et al. [15]. In this work, we used baseline static amyloid-PET scans acquired using FMT or FBB and corresponding visual read labels from 1316 participants across 10 parent cohorts. Participant inclusion criteria are detailed in Online Resource 1 (S1). Visual reads were performed by certified nuclear physicians in accordance with tracer-specific guidelines, alongside self-reported confidence scores for each label. All PET images underwent standardised preprocessing, harmonisation and quantification pipelines as described by Bollack et al. [27] and Shekari et al. [28]. This included semi-qualitative analysis performed using an IXICO-designed pipeline to generate segmentation masks and SUVR and Centiloid (CL) quantification measures for each participant [29]. This provided global and regional measures across 13 primary composite regions of interest (ROIs) using a range of reference regions: cerebellar grey matter, pons, subcortical white matter, and the whole cerebellum. Throughout this study, values were taken with reference to the whole cerebellum in line with existing studies [30].

A summary of the dataset characteristics is given in Table 1. Example PET scans from visually positive and negative participants with both tracers are shown in Figure 1a. The distribution of CL values stratified by visual read label is shown in Figure 1b, with a ‘grey-zone’ shown based on cut-off values defined by Collij et al. [31].

**Figure 1.**
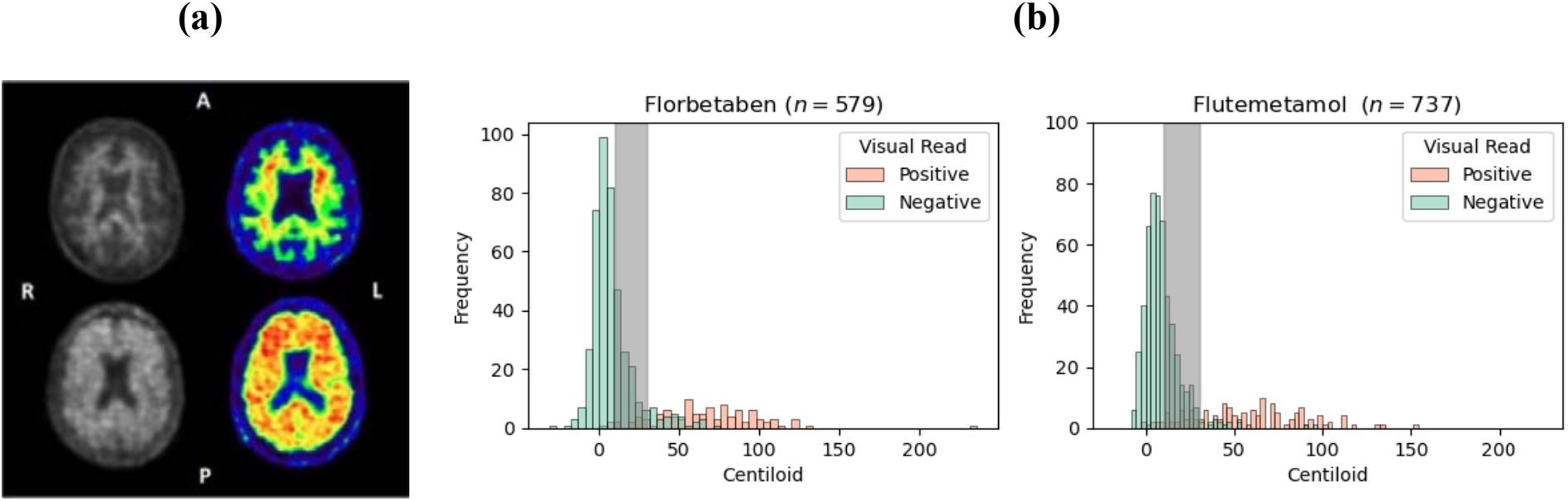
(a) Four example amyloid-PET scans from the AMYPAD dataset. Top-left: Visually negative, FBB. Top-right: Visually negative, FMT. Bottom-left: Visually positive, FBB. Bottom-right: Visually positive, FMT. Image reproduced from Alves et al. [15] **(b)** Centiloid distribution stratified by visual read label for each tracer. The typical grey-zone between 10 and 30 CL is shaded in grey, using the cut-off values described by Collij et al. [31].

**Table 1.** AMYPAD sample characteristics. The total sample consisted of 1316 participants. The mean and standard deviation is given for individuals with positive and negative labels based on visual reads. For each feature, the number of participants *n* is given after participants with missing data are removed. Global cortical average SUVR and CL values are shown based on the LEAP [29] atlas using the whole cerebellum as a reference region. For the global CDR score, the percentage of participants with CDR=0 (normal cognition) is provided. All other participants had a CDR global score of 1 (mild dementia). Abbreviations: VR = visual read, CDR = Clinical Dementia Rating, FMT = flutemetamol, SUVR = standardised uptake value ratio, CL = Centiloid, gca = global cortical average, std. = standard deviation.

| **Feature** | **Sample characteristics** |  |  |
|  | VR | n | mean ± std./% |
|---|---|---|---|
| Age | All | 1316 | 67.8 ± 8.84 |
|  | Positive | 273 | 71.7 ± 8.54 |
|  | Negative | 1043 | 66.8 ± 8.63 |
| Sex<br>(% female) | All | 1316 | 56.9 |
|  | Positive | 273 | 49.8 |
|  | Negative | 1043 | 58.8 |
| CDR *global*<br>(% CDR=0) | All | 1279 | 83.5 |
|  | Positive | 262 | 70.7 |
|  | Negative | 1017 | 86.9 |
| APOE4<br>(% positive) | All | 1276 | 37.5 |
|  | Positive | 254 | 59.3 |
|  | Negative | 1022 | 31.7 |
| Tracer<br>(% FMT) | All | 1316 | 56.0 |
|  | Positive | 273 | 59.7 |
|  | Negative | 1046 | 55.0 |
| SUVR*gca* | All | 1207 | 1.12 ± 0.21 |
|  | Positive | 252 | 1.44 ± 0.24 |
|  | Negative | 955 | 1.05 ± 0.09 |
| CL*gca* | All | 1207 | 19.4 ± 27.9 |
|  | Positive | 252 | 60.2 ± 32.6 |
|  | Negative | 955 | 8.63 ± 12.1 |

### 2.2. Model training and evaluation

Averaged static PET volumes were used as inputs with visual reads as labels to reflect the process of routine clinical visual interpretation. A 3D convolutional neural network (CNN) was trained using 80% (n=1053) of the baseline scans and visual reads in a supervised manner. This sample size is comparable with Fan et al.’s existing work [2]. The remaining 20% (n=263) was set aside as a held-out test set, including 54 scans from a single, held-out parent cohort. Stratified random sampling was used to ensure that the distribution of positive and negative cases remained consistent between the training and test sets. The ResNet architecture was used as a popular architecture in image classification tasks. More specifically, the ResNet-18 was chosen as one of the smaller ResNet variations, reducing the memory overhead with evidence of high image classification accuracy from existing studies [33], [34]. Model hyperparameters were fixed, based on previous work [25]. A schematic representation of the ResNet-18 architecture is shown in Figure 2.

**Figure 2.**
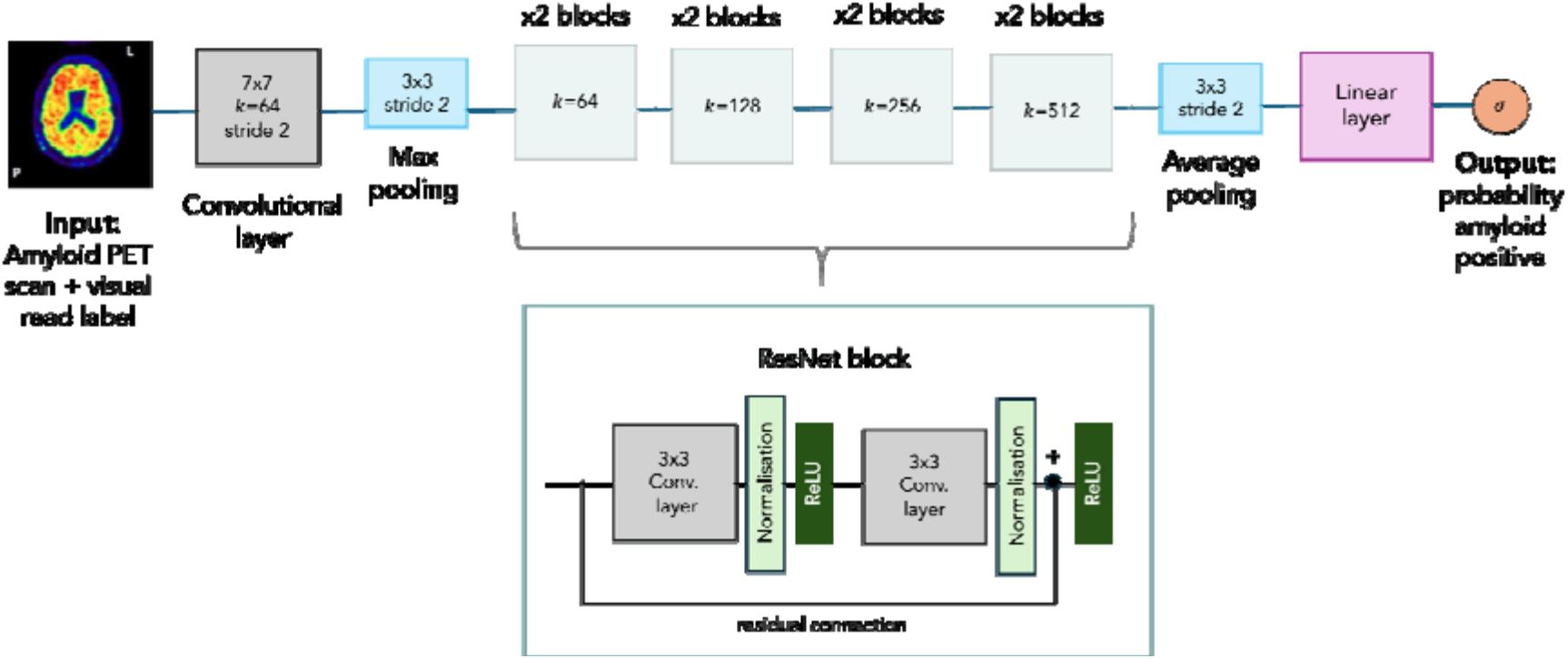
Diagram of the inputs, output and deep learning model architecture. Model parameters were chosen based on the original ResNet-18 implementation described by He et al. [32].

We used the monai library to train a model to classify amyloid positive and negative PET volumes using the assigned visual reads as labels in a supervised manner. Minimal preprocessing was applied: reorientation, resampling, resizing with padding or cropping followed by global min-max intensity normalisation. Since volumes were co-registered in native space and to avoid bias due to orientation or size, data augmentation was applied during training. This included random affine transformations (translations, scaling and rotations), random left-right flipping and Gaussian noise were applied with a probability of 0.33. To account for class imbalance, a weighted binary cross-entropy loss function was used during training. Early stopping was also employed to prevent overfitting by monitoring the validation loss with a patience of 10 epochs. Models were trained for 50 epochs, using the stochastic gradient descent (SGD) optimiser and an initial learning rate of 0.01. The learning rate was reduced by a factor of 0.1 and patience of 10 epochs. Model performance was assessed by computing the balanced accuracy (BACC), area-under-the-precision-recall-curve (AUPRC), area-under-the-receiver-operator-characteristic curve (AUROC) and reporting the confusion matrix within the test set. 95% confidence intervals (CI) were estimated using 1,000 bootstrap resamples of the held-out test set.

### 2.3. Explainable AI Methods

After model training, ten post-hoc XAI methods were applied to generate saliency maps for individual predictions within the held-out test set. These included backpropagation, guided backpropagation, gradient-based class activation mapping (Grad-CAM), guided Grad-CAM, LRP, Shapley additive explanations (SHAP), LIME, IG, input times gradient (InputXGradient) and occlusion. The XAI methods were chosen based on their compatibility with the 3D ResNet architecture and represent a range of widely applied techniques. Each method produces a saliency map indicating the image regions that contributed most strongly to the model prediction, although the underlying assumptions, spatial resolution, and computational requirements differ. A summary of the evaluated methods is provided in Table 2. Implementation details are provided in Online Resource 1 (S2). Saliency maps were rectified using a ReLU operation and normalized to a range of 0-1. For visualization only, maps were thresholded at the 90th percentile to highlight the most salient regions. All quantitative analyses were performed on the un-thresholded normalized maps.

**Table 2.**
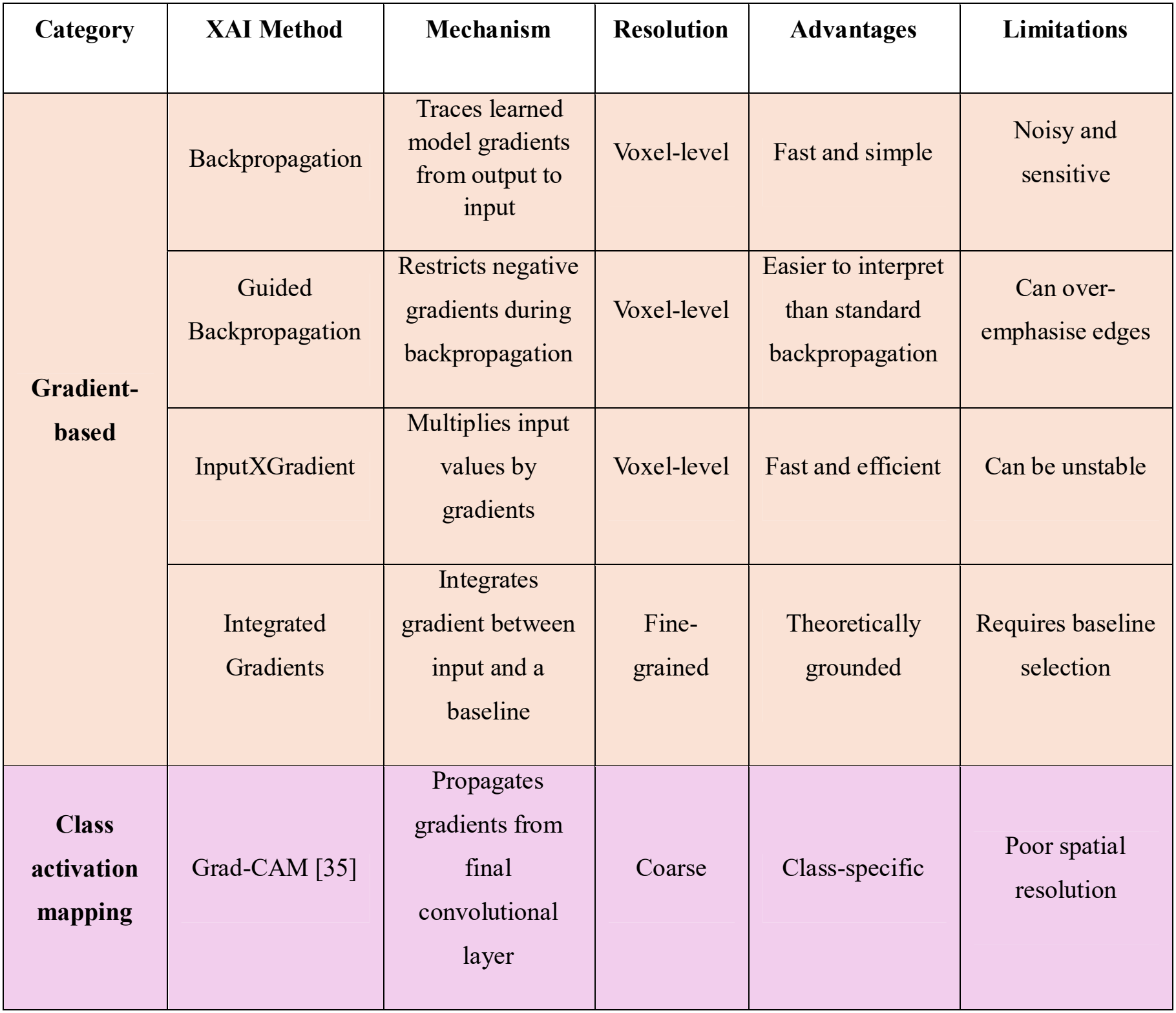
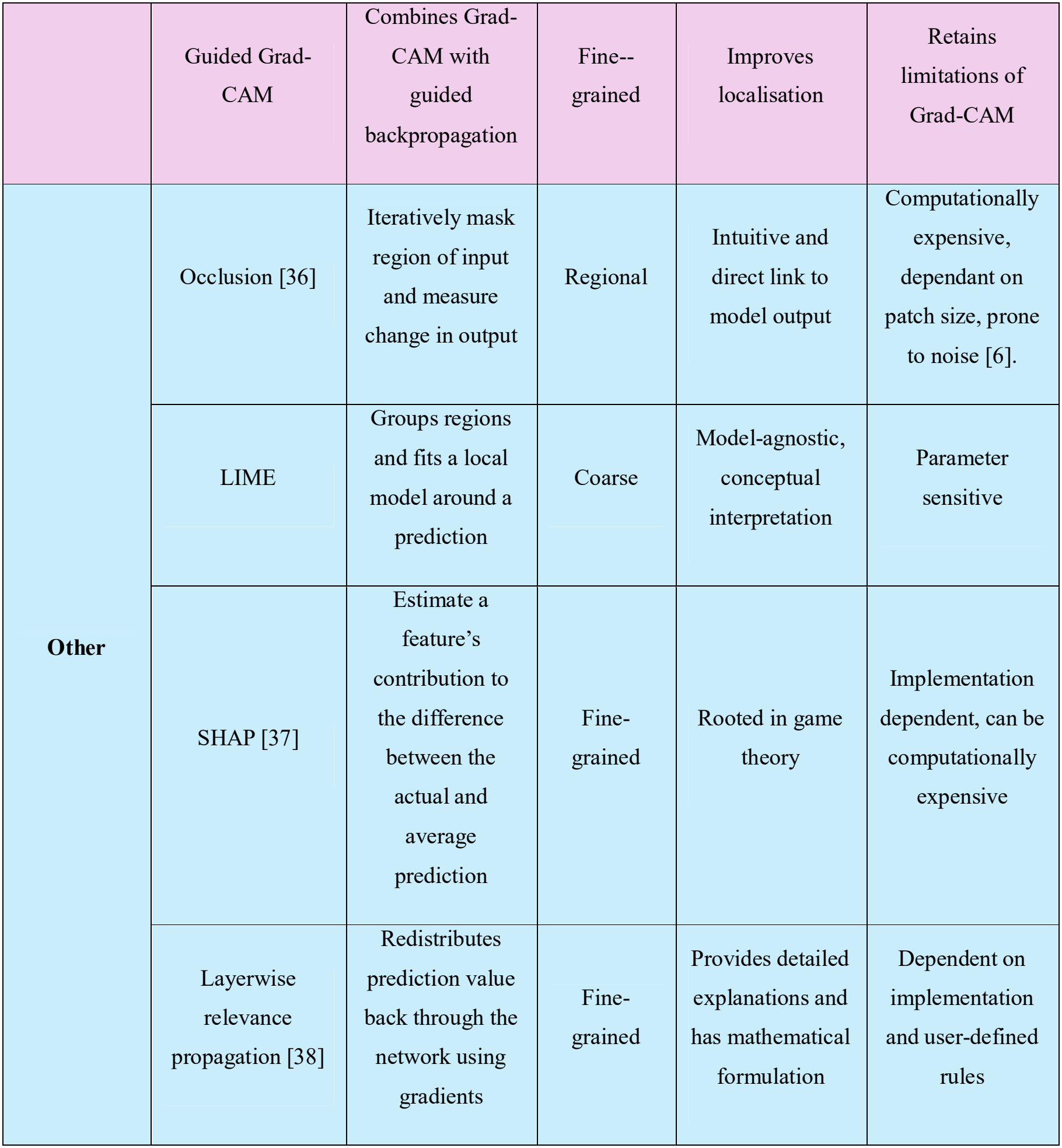
Summary of the explainable artificial intelligence (XAI) methods. Ten post-hoc XAI methods were applied to the trained amyloid-PET classification model. Methods are grouped into gradient-based, class activation mapping and other. spatial resolution, principal strengths and key limitations. Abbreviations: Grad-CAM, gradient-weighted class activation mapping; SHAP, SHapley Additive exPlanations; LIME, Local Interpretable Model-agnostic Explanations.

### 2.4. Qualitative validation

Saliency maps were produced for each test participant using all ten XAI methods and examined visually to observe which methods converged on similar regions and assess the individual specificity of model saliency. Whilst quantitative metrics are useful for comparing and evaluating the quality of XAI outputs, in practice visual assessment of saliency maps holds the most promise for addressing the lack of trust in black-box predictions. Individual-level saliency maps can be combined and averaged to observe group-level saliency patterns, for example exploring which regions are most salient for participants who received the FBB tracer versus FMT.

### 2.5. Quantitative validation

To quantitatively assess the biological alignment of salient regions identified by each method, saliency maps were segmented using participant-specific segmentation masks. The average saliency intensity were correlated with the regional SUVR values across the 13 primary composite regions. These composite regions were the temporal cortex, medial, lateral and parietal, temporal cortex, frontal cortex, occipital cortex, gyrus rectus, anterior cingulate, middle cingulate, posterior cingulate, precuneus, basal ganglia and thalamus [29].

Segmentation masks and pre-computed regional SUVR values were only available for 223 out of the 263 test participants, therefore only these subjects were included in the quantitative analyses (the additional inclusion criteria is detailed in Online Resource 1 (S3)). Since this analysis involves comparing intensities on a regional level, in addition to ReLU and scaling, gaussian smoothing (σ=1.5) was applied to the normalised saliency maps to reduce the effect of different resolutions across XAI methods. This is also a common step taken to enhance the quality of explanations in similar evaluation studies [39]. The mean pixel intensity within each subregion was averaged across each ROI. The Pearson correlation coefficient (r) was used to quantify the agreement between the regional PET quantification measure and the mean intensity in the saliency map. This aims to capture whether there is a relationship between the saliency map intensities and amyloid uptake.

Regional saliency map intensities were then used to assess the fidelity of the explanations. Subject segmentation masks were used to occlude each ROI with zero intensity. The change in model performance, Δ*p* = *p_original_* − *p_perturbed_*, was recorded for the different methods across the ROIs. First, this was averaged across the test subjects, providing context on the model’s sensitivity to each region. Then the correlation between the regional intensities and Δ*p* was used to quantify whether high saliency is indicative of the effect on the model. This analysis is like the prior assessment of biological alignment, but instead of relating intensities to amyloid burden the correlation is taken with respect to the model’s predictions.

### 2.6 Reporting guidelines

No formal study protocol was prepared, and the study was not prospectively registered. There was also no patient or public involvement in this study. The manuscript was reported in accordance with the TRIPOD+AI [40] guidelines for studies describing the development and validation of artificial intelligence prediction models. A completed checklist is provided in Online Resource 2.

## 3. Results

### 3.1. Amyloid-PET positivity classification

The model’s test performance for amyloid-PET positivity classification is summarised in Table 3, reported across all test cases and stratified by tracer, with bootstrapped 95% CI. Figure 3 shows the test confusion matrix across the three tracer groups. The model achieved a balanced accuracy of 89.1% and AUROC of 97.5% on the test set. The model performed slightly better on FMT PET scans, most notably in recall. The per-cohort accuracy and balanced accuracies are shown in Online Resource 1 (S4).

**Figure 3.**
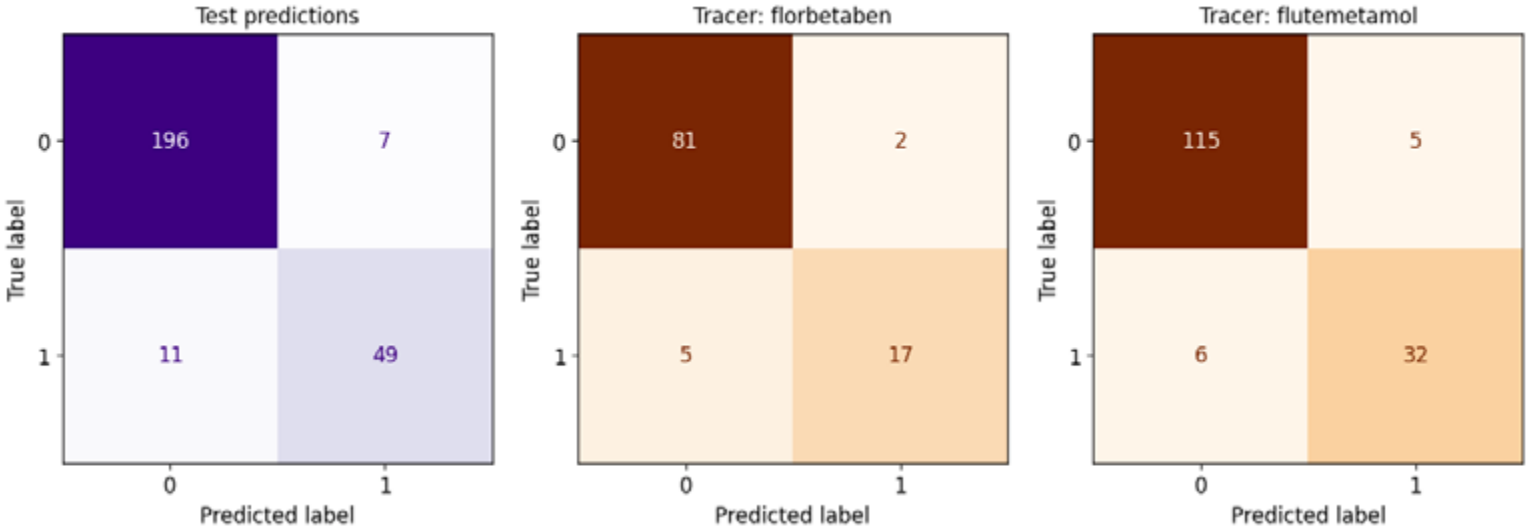
Confusion matrices for amyloid-PET classification model. Left = all test predictions, middle = florbetaben only, right = flutemetamol only.

**Table 3.** Amyloid-PET positivity classification performance. Confidence intervals (95%) for were estimated using 1,000 bootstrap resamples of the held-out test set. Orange row: the performance across all test samples. Pink rows: tracer-specific test performance. Abbreviations: (B)ACC = (balanced) accuracy, AUPRC = area-under-the-precision-recall-curve, AUROC = area-under-the-receiver-operator characteristic curve, PRE = precision, REC = recall, FBB = florbetaben, FMT = flutemetamol.

| Tracer group | Test Performance [95% CI] |  |  |  |  |  |
|  | ACC | BACC | AUROC | AUPRC | PRE | REC |
|---|---|---|---|---|---|---|
| All (n=263) | 93.2<br>[89.7-95.8] | 89.1<br>[83.4-93.8] | 97.5<br>[95.6-98.9] | 93.4<br>[88.0-97.0] | 87.5<br>[77.6-95.5] | 81.7<br>[70.5-91.0] |
| FBB (n=105) | 93.3<br>[88.5-97.1] | 87.4<br>[77.5-95.6] | 96.7<br>[93.3-99.3] | 90.9<br>[80.8-97.8] | 89.5<br>[72.2-100.0] | 77.3<br>[57.9-93.8] |
| FMT (n=158) | 93.0<br>[89.2-96.8] | 90.0<br>[83.9-95.8] | 98.4<br>[96.7-99.6] | 95.4<br>[90.5-98.8] | 86.5<br>[73.9-97.0] | 84.2<br>[71.9-94.7] |

### 3.2. Model explanations across XAI methods

Saliency maps produced by each method are shown for a correctly predicted amyloid-positive participant and a correctly predictive amyloid-negative participant in Figure 4, with mid-stack slices along the axial, coronal and sagittal planes. Both participants received the FBB tracer. These maps provide visual evidence for the differences between model explanations across XAI methods and importantly, for individual test participants. Notably, Grad-CAM saliency maps were very diffuse, with little to no anatomical specificity. Similarly, occlusion and LIME produced the coarsest maps due to the chosen method parameters, which were balanced against computation cost. Despite this, the regions identified by LIME in the amyloid-positive participant broadly aligned with areas of elevated tracer uptake in the PET image. Likewise, the LRP saliency maps showed strong correspondence with the PET signal, with clear differences in the spatial distribution of relevance between the amyloid-positive and amyloid-negative participants. backpropagation, guided backpropagation, guided Grad-CAM, Integrated Gradients, Input×Gradient, and Gradient SHAP produced more fine-grained saliency maps. Integrated Gradients, Input×Gradient, and SHAP showed the greatest qualitative agreement, consistently highlighting posterior cortical regions, particularly areas corresponding to the posterior cingulate cortex and precuneus, which are commonly associated with amyloid accumulation in AD. Whilst individual-level explanations provide the most clinically informative insights for decision support, group-averaged maps were also generated to evaluate whether the model learned tracer-specific saliency patterns. These results are provided in Online Resource 1 (S5).

**Figure 4.**
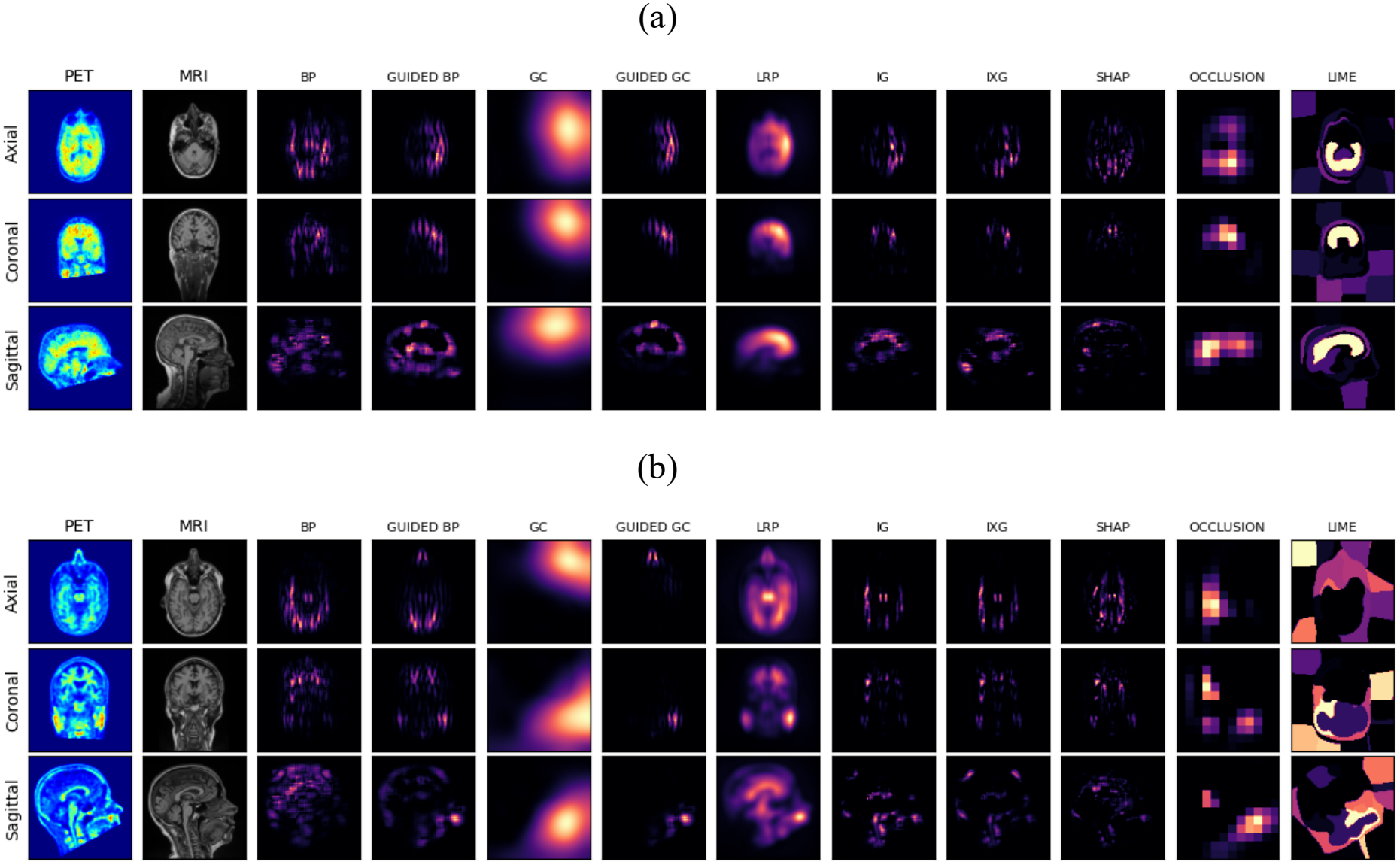
Model explanations produced by 10 XAI methods for: (a) a correctly predicted, amyloid positive participant (CL > 30 = 83.9, tracer = FBB) and (b) a correctly predicted amyloid negative participant (CL < 10 =-4.1, tracer = FBB) from the held-out test set. Abbreviations: BP = Backpropagation, GC = Grad-CAM, LRP = Layer-wise Relevance Propagation, IG = Integrated Gradients, IxG = InputXGradient, SHAP = Gradient SHAP, LIME = Local Interpretable Model Explanations, FBB = florbetaben.

### 3.3. Saliency and SUVR correspondence

Table 4 reveals the differences and effect sizes in the regional SUVR values between amyloid positive and negative test participants with available data (*n*=223; *n*_VR+_=48, *n*_VR−_=175). All regions showed a statistically significant difference, with the largest effect size shown in the precuneus followed by the parietal cortex and posterior cingulate.

**Table 4.**
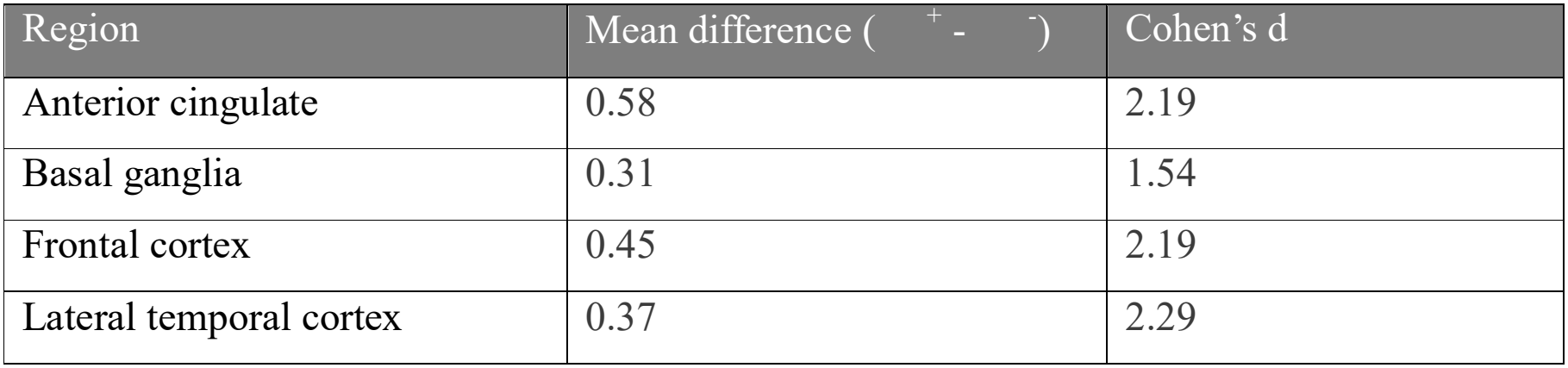
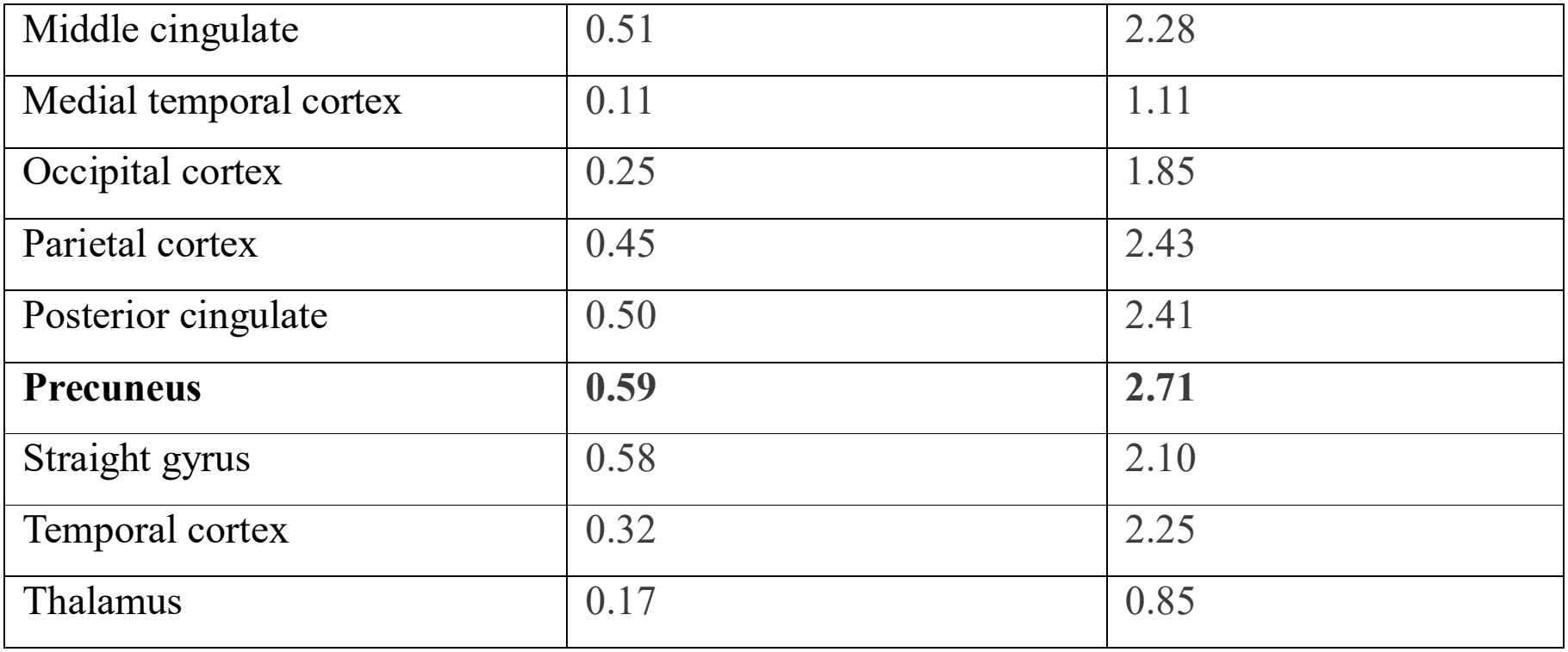
Mean difference in regional SUVR between visually amyloid positive and amyloid negative test participants (*n*=223; *n*_VR+_=48, *n*_VR−_=175). The region with the largest effect size (Cohen’s d) is shown in **bold**. All regional differences were statistically significant when tested using Welch’s t-test and Benjamin Hochberg (BH) adjusted p-values (all p < 0.00001) [41].

To ascertain whether these differences are reflected in identified salient regions, Pearson’s r was computed between regional saliency map intensity and regional SUVR values as shown in Figure 5a. For most methods, the strength of the correlation depended greatly on the ROI being considered. The highest correlation was obtained by using the guided backpropagation method, with Pearson’s r values of 0.83 in the straight gyrus. Across the methods, the straight gyrus was in the top 3 regions with the highest Pearson’s r for eight out of ten methods. Some XAI methods were more region-sensitive than others, with Pearson’s r values ranging from -0.54 to 0.83 overall. This is captured in Figure 5b which summarises the range in Pearson’s r across the 13 ROIs as boxplots. The variability was smallest for the guided Grad-CAM method and largest for the occlusion method.

**Figure 5.**
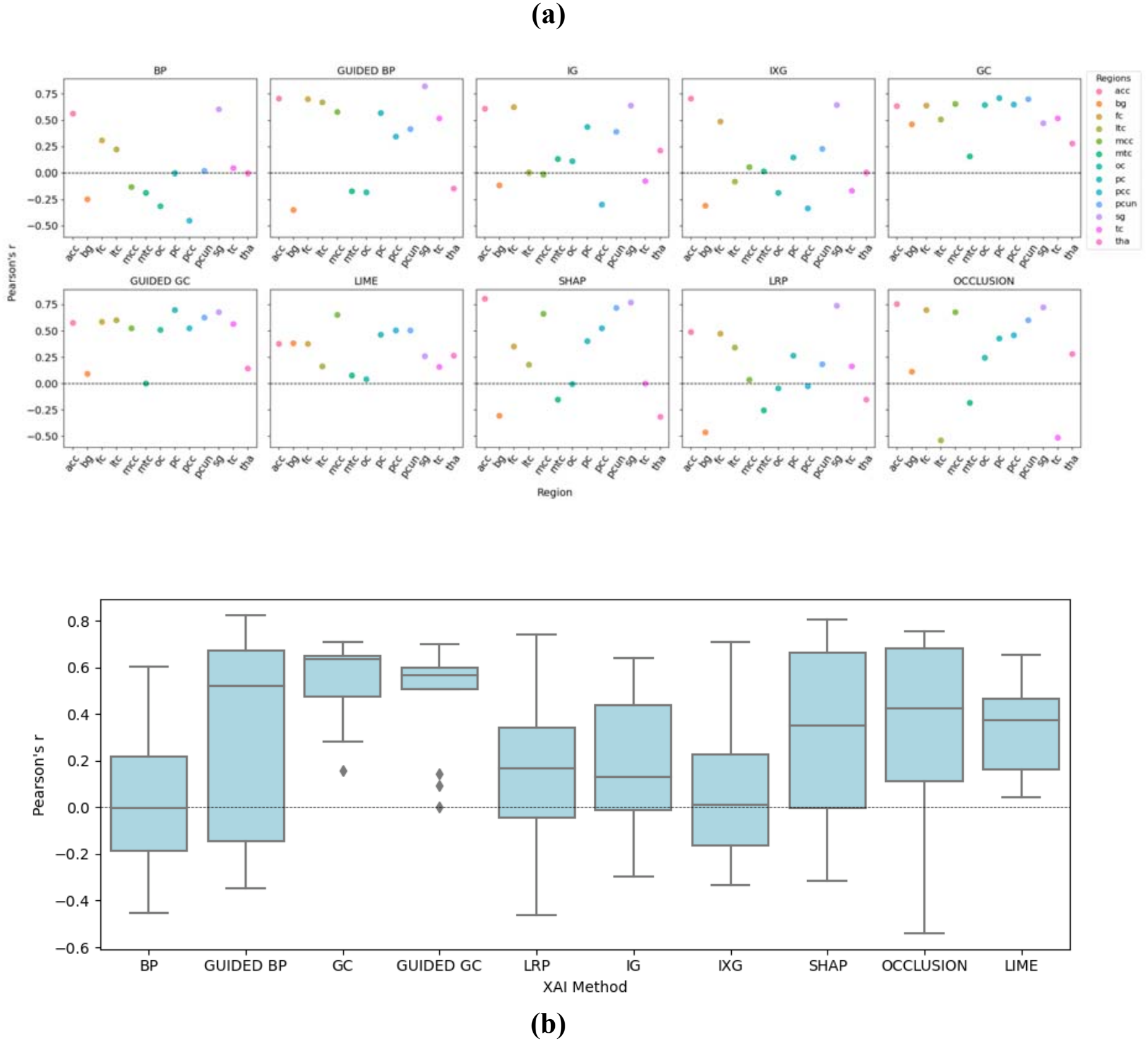
(a) Scatter plot of Pearson’s r between regional saliency map intensities and SUVR values across XAI methods and regions. Each colour corresponds to one of 13 ROIs defined by the LEAP pipeline [29]. The dotted line represents Pearson’s r = 0. **(b)** Box plot summarising variability in Pearson’s r between regional saliency map intensities and SUVR values across the 13 ROIs. Abbreviations: acc = anterior cingulate, bg = basal ganglia, fc = frontal cortex, ltc = lateral temporal cortex, mcc = middle cingulate, mtc = medial temporal cortex, oc = occipital cortex, pc = parietal cortex, pcc = posterior cingulate, pcun = precuneus, sg = straight gyrus, tc = temporal cortex, th = thalamus, BP = Backpropagation, GC = Grad-CAM, LRP = Layer-wise Relevance Propagation, IG = Integrated Gradients, IxG = InputXGradient, SHAP = Gradient SHAP, LIME = Local Interpretable Model Explanations.

### 3.4. Fidelity of model explanations

Figure 6 summarises the differences in the model’s predicted probability Δ*p* across perturbed PET scans in the test subset (n=223), where each ROI was occluded with an intensity of zero. Positive differences indicate that the predicted probability of amyloid positivity was reduced when the region was occluded. The reduction was significant for all of the ROIs when tested using two-sided Wilcoxon signed-rank tests with a Bonferroni-corrected p-value < 0.001. However, the variability in Δ*p* highlights that the contribution of each region to the prediction is participant-specific.

**Figure 6.**
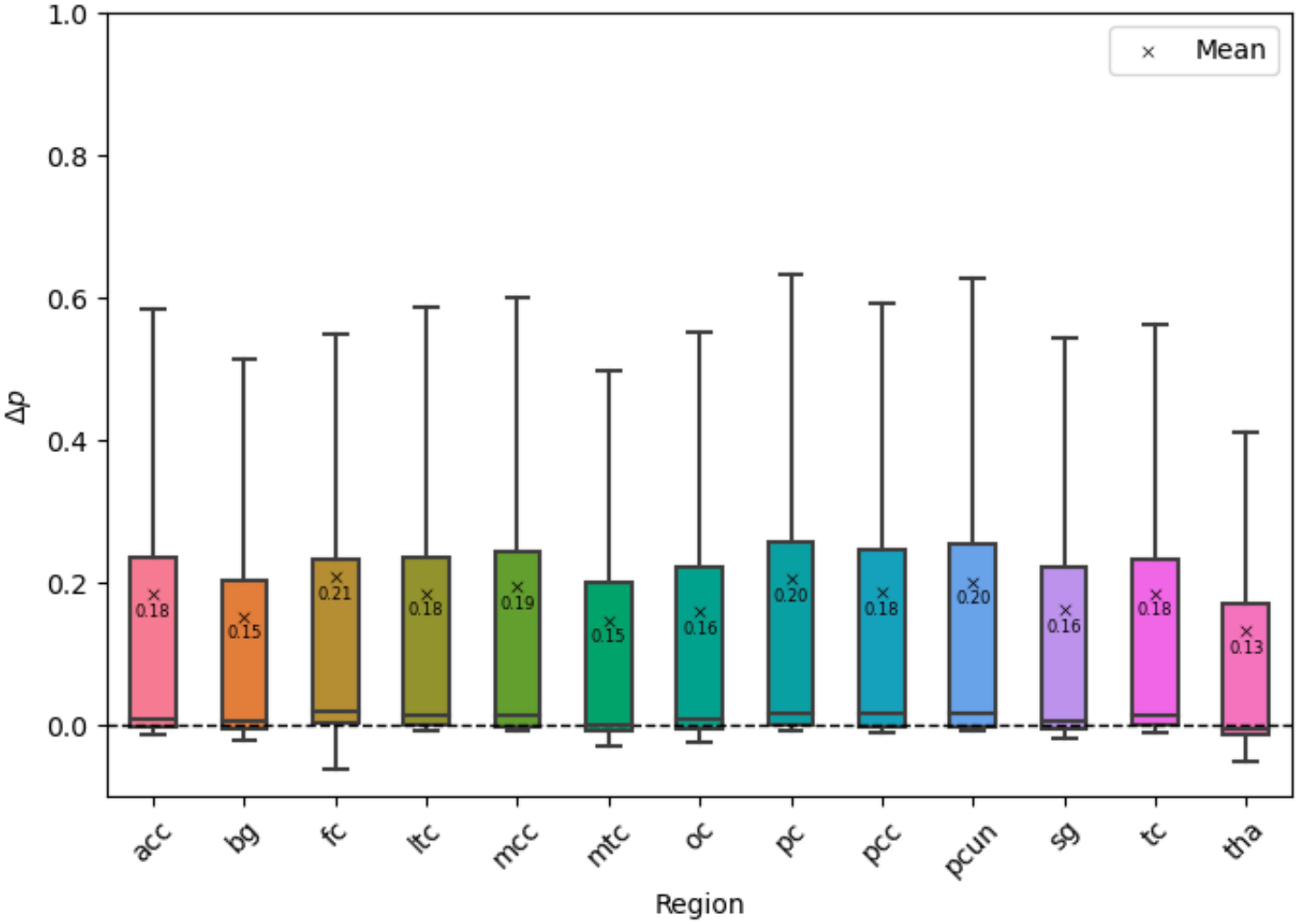
Box plots displaying the model’s sensitivity to occluded regions as the absolute change in the predicted probability Δ*p = p_original_-p_perturbed,_* across a subset of test participants (n=223). Positive Δ*p* indicates that the model-predicted probability of amyloid positivity decreased when the region was occluded. Mean values are displayed within each box. Whiskers denote 1.5 times the interquartile range and outliers are not shown. The dotted line represents no difference in Δ*p*. Abbreviations: acc = anterior cingulate, bg = basal ganglia, fc = frontal cortex, ltc = lateral temporal cortex, mcc = middle cingulate, mtc = medial temporal cortex, oc = occipital cortex, pc = parietal cortex, pcc = posterior cingulate, pcun = precuneus, sg = straight gyrus, tc = temporal cortex, th = thalamus.

Figure 7a displays Pearson’s r between Δ*p* and regional saliency to capture how well model saliency reflects model behaviour. A high Pearson’s r indicates that the attributed saliency is linearly correlated with the effect on the predicted model probability when that region was occluded. The methods with the strongest fidelity based on this experiment were Grad-CAM, and guided Grad-CAM (all ROIs r > 0). Occlusion and LIME also showed a high correlation but with more variability across the ROIs. The method with the lowest fidelity across the 13 regions was backpropagation. For Grad-CAM, the region with the highest Pearson’s r was the parietal cortex (r=0.89) followed by the precuneus (r=0.88) as shown in Figure 7b. For guided Grad-CAM, the strongest correlation was in the precuneus (r=0.79).

**Figure 7.**
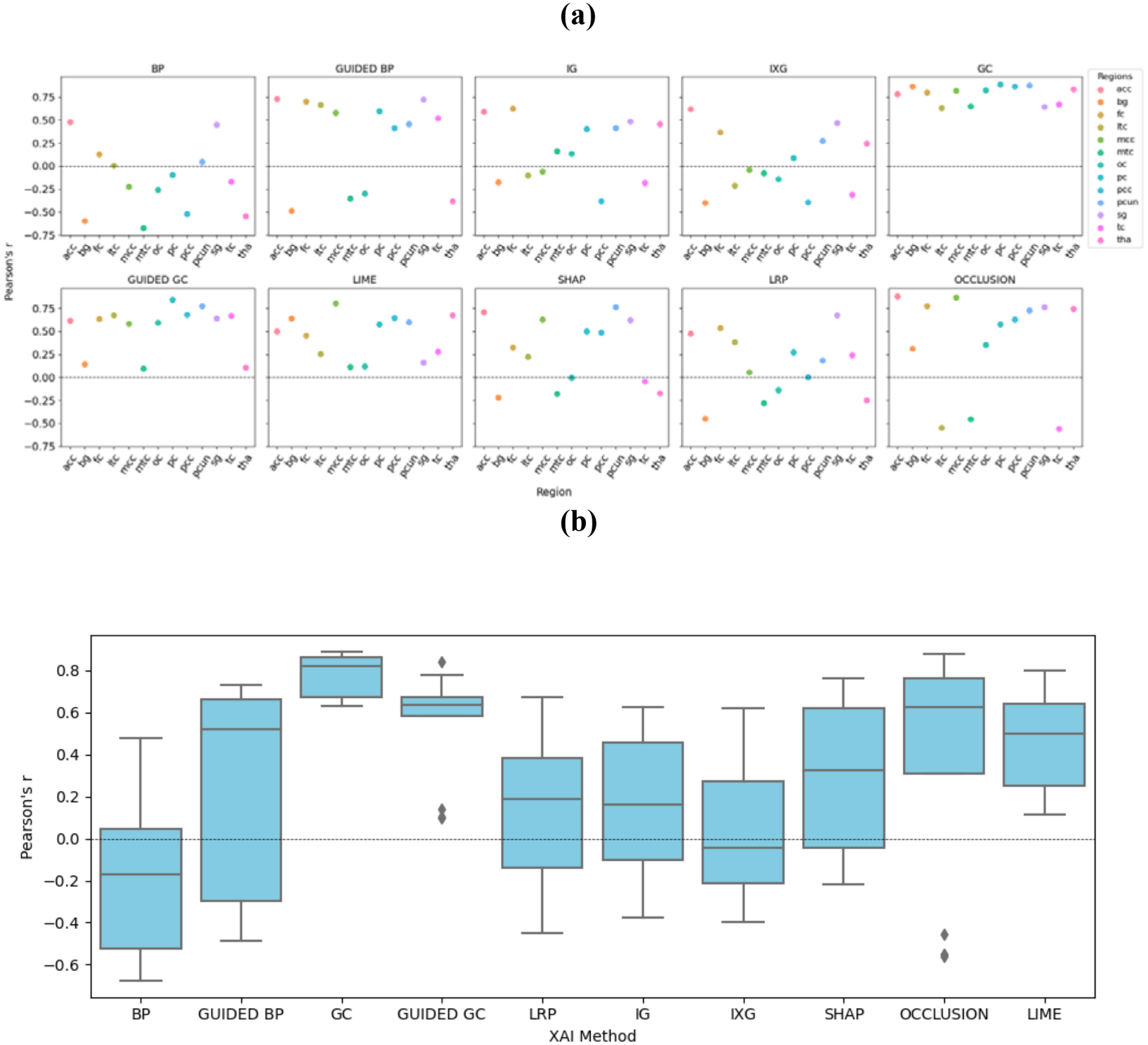
(a) Scatter plot of Pearson’s r between regional saliency map intensities and Δ*p* across XAI methods and occluded regions. **(b)** Box plot of Pearson’s r between regional saliency map intensities and Δ*p* across the 13 ROIs. Abbreviations: BP = Backpropagation, LIME = Local Interpretable Model Explanations, LRP = Layer-wise Relevance Propagation, IG = Integrated Gradients, GC = Grad-CAM.

### 3.5. Explanations for equivocal ‘grey-zone’ subjects

Although using AI to automatically classify amyloid positivity using amyloid-PET is not a common task in clinical practice, there are some cases that can be challenging to label. These may have low confidence scores for the visual reads [42] or CL values that fall within the grey-zone [31], [43]. Across the test set, 35 subjects had a global cortical average CL value in this range, raising questions around the certainty of the ground truth labels. Based on the model predictions and visual read assessment, five out of the 16 misclassified participants fell into this range (2/16 subjects were unknown). However, it is also important to consider that the visual reads may not always be a truly accurate ground truth as it has been shown that there is often a high level of subjectivity in this subset [30]. To explore this, four grey-zone participants in the test set were selected for further analysis. Figure 8 shows the guided Grad-CAM saliency maps, visual read label and certainty score, model amyloid-positive prediction and probability, and global cortical average SUVR and CL values for each grey-zone participant.

**Figure 8.**
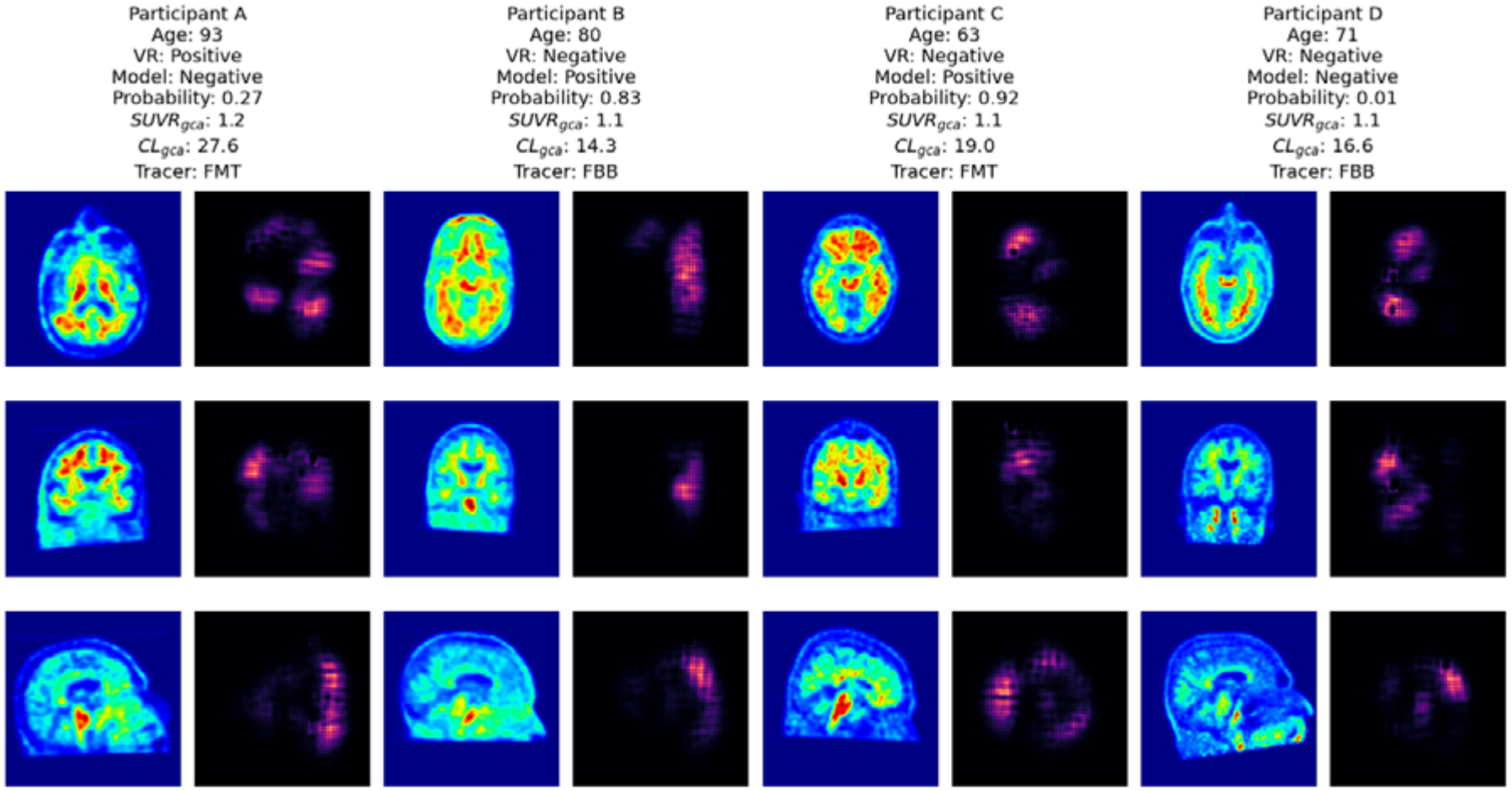
PET images and generated saliency maps for four ‘grey-zone’ participants, overlayed on each participant’s MRI scan. Saliency maps were generated using the guided Grad-CAM method. Mid-stack slices are displayed along different views. Visual read labels are shown alongside model predicted probability, participant age, tracer type and global cortical average Centiloid and Standardised Uptake Value Ratio (SUVR). Top row: axial plane, middle row: coronal plane, bottom row: sagittal plane. Abbreviations: CAM = class activation mapping, CL_gca_ = global cortical average Centiloid value, FMT = flutemetamol, FBB = florbetaben.

## 4. Discussion

This study presents a framework for evaluating XAI methods using the task of amyloid-PET classification. While previous research on XAI validation has relied on qualitative assessments or generic robustness metrics, our approach incorporates domain-specific PET imaging measures to assess explanation quality. Guided Grad-CAM demonstrated strong correspondence with regional amyloid burden while producing saliency maps with clear regional specificity. These findings are broadly consistent with prior reports highlighting the utility of CAM-based approaches in medical imaging applications [17], [53]. Regions associated with early amyloid accumulation such as the precuneus, and straight gyrus (gyrus rectus) produced the strongest correlations across several XAI methods, reflecting the model’s ability to identify features that are relevant in a pre-clinical cohort.

### 4.1. Combining qualitative and quantitative assessments is critical when comparing XAI outputs

Qualitative assessments reflect the practical utility of the explanation whilst quantitative assessments enable objective comparisons between different methods. Grad-CAM saliency maps had the strongest correlation to regional SUVR values on average across the 13 ROIs (r=0.54±0.17) and change in model predicted probability (r=0.78±0.10). However, visual assessment of Grad-CAM maps (Figure 4) shows that maps were very diffuse often attributed saliency to regions outside the brain. This behaviour has been frequently reported as a criticism of Grad-CAM explanations in other neuroimaging applications [25]. In contrast, with guided backpropagation and guided Grad-CAM, the saliency maps had higher spatial resolution and still aligned well with regional SUVR and model fidelity. For example, guided backpropagation saliency correlated with SUVR burden within the straight gyrus with Pearson’s r of 0.83. The XAI methods also ranked differently across the two quantitative experiments. Fidelity focuses on the model prediction value whilst alignment compares saliency against an external reference. Therefore, methods tied intrinsically to model outputs such as occlusion are likely to show high fidelity, but not necessarily high alignment. Using different evaluation criteria allows for a more comprehensive assessment of explanation quality.

### 4.2. The most salient regions were those associated with early amyloid accumulation

The regions with the largest effect size between amyloid positive and negative individuals were the precuneus, parietal cortex and posterior cingulate. As such, when classifying amyloid positivity, one would expect these regions to be the most informative. When measuring the relationship between saliency and the effect on the model’s prediction, the methods with the highest fidelity were Grad-CAM and guided Grad-CAM. Both methods showed the strongest relationship in these regions with high Pearson’s r values in both the parietal cortex (r=0.89 and r=0.84 (guided)) and precuneus (r=0.88 and r=0.79 (guided)). When measuring the alignment between saliency and SUVR, almost all XAI methods found the strongest correlation in the straight gyrus.

These results align with existing literature that has shown that the precuneus, a region within the default mode network and associated with executive function, is particularly sensitive in preclinical AD cohorts [44]. The precuneus is also significant as it is highly metabolically active, making it an informative AD biomarker fluorodeoxyglucose (FDG)-PET studies [45]. Similarly, the straight gyrus is also a region associated with the earliest uptake signal, particularly in presymptomatic cases, and has been found to develop amyloid plaques, even before the precuneus or prefrontal cortex [46]. Given that the AMYPAD PNHS cohort consisted of individuals with CDR < 1, these results provide evidence of the model’s ability to infer which regions are most useful for discriminating between the two groups based given their early stage. Future work could compare such findings to a model trained on individuals that are symptomatic, to investigate whether the identified salient regions shift depending on the individual’s position along the AD continuum.

### 4.3. Tracer differences

The model was trained using the visual reads assigned on a consensus of multiple readers across two tracers (FMT and FBB) which could introduce bias due to the slight imbalance across the training dataset (45% FBB, 55% FMT). Each tracer has different protocols for processing, quantification and performing visual reads (see Figure 1a). They also have different uptake mechanisms, with FMT tending to show higher non-specific white matter binding, and FBB often producing sharper grey–white matter contrast, particularly in cortical regions [47]. FMT has also been shown to better reflect amyloid burden in regions such as the striatum when compared with FBB [48]. In a supervised deep learning framework, this variability in tracer signal and contrast might impact the feature extraction, generalisability and robustness of trained models across different tracers.

Despite this, the results in Table 3 indicate that the model’s predictive performance was stable across both tracers in the test set. Additionally, the tracer-averaged saliency maps (see Online Resource 1 S5) highlighted minimal spatial differences between the regions found to be informative for predicting amyloid positivity. The observed intensity differences are likely to be due to noise and global intensity distribution variability between the two tracers, exacerbated by the difference in the tracer group sizes. The fact that the model appears to have identified tracer-invariant informative regions aligns with previous studies that demonstrated robust predictive performance in unseen tracers [2].

### 4.4. Individual-level explanations can be useful for equivocal cases

From a clinical perspective, although group-level explanations offer insights into model behaviour, individual-explanations offer the most promise for personalised medicine approaches [49]. The predictions from an AI-based tool can serve as an additional rater or used to determine which brain regions are most sensitive to amyloid-burden. For example, disagreements between the model and visual read label can be interrogated further to see whether this occurs more frequently for equivocal cases (Online Resource 1 S6). Additionally, model explanations can be particularly valuable for improving interpretability, and providing useful context for unclear cases. Figure 8 shows saliency maps produced using guided Grad-CAM are shown for four ‘grey-zone’ test cases. Firstly, these results demonstrate that model explanations are participant-specific. Also, since the model was trained in native space, the resulting saliency maps are reflective of their individual anatomy. This is a desirable feature of XAI, as patient-specific explanations can play an assistive such as directing radiologists to salient regions for equivocal cases.

Also, a certainty score was assigned to each visual read to denote the reader’s confidence in the assessment. The distribution of model probability scores grouped by certainty score is shown in Online Resource 1 (S7). Whilst participant A was labelled as visually positive, the certainty score was 3 out of 5 and the model’s prediction was amyloid negative. Determining which is correct is non-trivial but provides an example case where further monitoring or imaging measures could be requested for clarification. When the model is in favour of a positive label, attention is concentrated in cortical regions and white matter. In contrast, for a true negative prediction (participant B), visual inspection highlights that the model focuses largely on the brain stem and cerebellum region. Since saliency maps have been thresholded to include positive contributions only (intensities>0), the lack of relevant salient regions can be used to explain this prediction, as the cerebellum is a commonly used reference region due to its low amyloid deposition and low variability between individuals.

### 4.5. Limitations

Several limitations should be considered when interpreting these findings. First, the evaluated XAI methods differ substantially in their native spatial resolution, parameters and characteristics. Although all saliency maps underwent the same post-processing pipeline, such as smoothing and intensity normalization, methods such as LIME, Grad-CAM and occlusion inherently produce coarser saliency maps than voxel-wise, gradient-based approaches. These differences can influence region-level summary statistics and therefore affect quantitative comparisons between methods. The impact of post-processing choices is a reported challenge in existing XAI research [50], and therefore it is important to clearly define these steps to ensure that findings are reproducible.

Second, XAI outputs are sensitive to implementation and parameter choices. For example, occlusion-based explanations depend on the selected patch size and stride, while quantitative analyses relied on normalized saliency intensities as a proxy for feature importance. Although these choices were applied consistently across methods, alternative parameterizations may yield different rankings of explanation quality. This highlights the importance of transparent reporting and standardized evaluation procedures in XAI studies.

The AMYPAD PNHS cohort is predominantly comprised cognitively normal individuals with relatively early-stage amyloid pathology. All participants had a Clinical Dementia Rating^®^ (CDR) score less than 1 and 83.5% had a CDR score of 0. The results in Figures 5 and 7 are supported by evidence highlighting the role of the precuneus in early-AD amyloid-PET imaging [44], [51]. However, the identified associations between saliency patterns and regional amyloid burden may not generalize to symptomatic populations with more advanced disease. In fact, stronger effects may be observed by performing a similar analysis on dementia patients who are likely to have more advanced AD pathology and therefore a higher amyloid burden. Future work should evaluate these findings in external, independent cohorts spanning a broader range of disease severity and clinical presentations.

Finally, our evaluation framework assumes that regions contributing strongly to amyloid-positivity classification should correspond to regions of elevated amyloid burden. However, model explanations cannot be expected to mirror human interpretation exactly. Deep learning models may exploit image characteristics such as local asymmetries or intensity relationships that contribute to prediction without directly reflecting disease pathology, resulting in unexpected saliency patterns. For example, some saliency maps exhibited lateralised patterns despite the largely bilateral nature of amyloid pathology, a phenomenon that has been reported previously in XAI studies [52], [53]. Others highlighted cerebellar regions that may reflect image normalisation or tracer distribution characteristics rather than direct pathological involvement. Consequently, discrepancies between saliency patterns and regional amyloid burden do not necessarily imply erroneous model behaviour but rather, highlight the distinction between explaining model decisions and explaining disease biology.

## 5. Conclusions

This work demonstrates that explainable AI methods can be evaluated using domain-specific measures that assess their correspondence to biological signals and how well they reflect model behaviour. Our findings show that explanation methods vary considerably in quality, emphasising the importance of combining quantitative and qualitative evaluation criteria. Beyond method comparison, this study also highlights the potential value of individual-level explanations in amyloid-PET classification, particularly for cases where visual interpretation may be less certain. The observation of similar saliency patterns across tracers also supports the feasibility of tracer-agnostic decision-support tools, although further work is required to establish the reliability of these methods in clinical practice. Overall, this work moves explainable AI evaluation beyond subjective visual assessment, demonstrating how quantitative measures can identify explanations that are not only technically plausible, but are also biologically meaningful.

## Declarations

### Ethical Approval

The AMYPAD PNHS study was granted ethical approval by the Medical Ethics Review Committee (Medisch Ethische Toetsingscommissie; METC) of Amsterdam University Medical Center (Amsterdam UMC) (approval number 2018.357), as well as the local ethics committees at all participating sites.

## Author Contributions

**Sophie A. Martin:** Conceptualization, Methodology, Software, Formal Analysis, Investigation, Data Curation, Writing – Original Draft, Visualization, Funding Acquisition. **L. Collij:** Writing – Review & Editing**. Leonard Pieperhoff:** Resources, Data Curation, Writing – Review & Editing. **Alle Meije Wink:** Resources, Data Curation, Writing – Review & Editing**. Emma S. Luckett:** Resources, Data Curation, Writing – Review & Editing**, Ariane Bollack:** Writing – Review & Editing, **David Vallez-García:** Resources, Data Curation, Writing – Review & Editing, **Frederik Barkhof:** Conceptualization, Resources, Data Curation, Writing – Review & Editing, Supervision. **James H. Cole:** Conceptualization, Resources, Writing – Review & Editing, Supervision. All authors have read and agreed to the published version of the manuscript.

## Code Availability

The code used for model development, evaluation, and explainability analyses is publicly available at https://github.com/sophmrtn/amypet-xai-val.

## Data Availability

The data used in this study were obtained from AMYPAD PNHS (Harmonized and Derived) dataset v202306 (https://doi.org/10.5281/zenodo.7963070). These data are accessible through the Alzheimer’s Disease Data Initiative (ADDI) FAIR Data Service, subject to formal approval.

## Consent to participate

Written informed consent was obtained from all individual participants included in the study.

