## Supplementary Information for "A comparative evaluation of explainable artificial intelligence methods applied to amyloid-PET positivity classification"

**S1. Participant inclusion flow chart**

\# unique AMYPAD participants

3368

+ whole cerebellum SUVR available

1323

+ PET scan can be read

1320

+ has visual read label

1316

**Figure S1**. Participant inclusion flow chart showing the total number of available participants in the AMYPAD PNHS cohort (n=3368) and the final sample used in this study with the required imaging and labelled data (n=1316).

**S2. XAI implementation and post-processing**

The XAI methods were applied using the captum [54] library (version 0.7) which is compatible with Pytorch [55] model architectures, where possible. However, some methods (e.g., Grad-CAM) could not be applied to ResNets naively because they were originally designed for CNNs without skip connections. Therefore, code from Otsuki et al. [56] was used to apply LRP to the ResNet model, which introduces a relevance splitting rule to define how relevance is propagated along residual blocks. The implementation of LRP for ResNet models [56] was adapted to be compatible with the monai architecture but no changes were made to the functionality. Due to computational demands of computing IG gradients for 3D inputs, the default parameter for the number of interpolation steps was modified from 50 to 10. The occlusion size was set to 16 with a stride of 8 as in the 2D scenario, but instead of patches, cubes were occluded instead. As before, rectified linear unit (ReLU) was applied to focus on positive contribution and saliency maps were normalised to an intensity range of 0 to 1.

**S3. Additional participant filtering applied for experimental analysis.**

| **Additional inclusion for analysis** | **# of participants** |
| --- | --- |
| Model performance test set (20% of total) | 263 |
| + has available segmentation mask | 243 |
| **+** has complete regional SUVR values | 238 |
| **Has mask and regional SUVR values** | **223** |

**S4. Within-cohort model performance**

To examine how robust the model performance was across the different parent cohorts that participants belonged to, the accuracy and balanced accuracy (balanced across tracer type) was computed per-cohort within the test set as shown in Figure S4. Cohort 5 (n=54) was used as a held-out cohort within the test set, such that no participants from cohort 5 were seen during training. These results demonstrate that the model performed similarly across all cohorts, although the balanced accuracy was noticeably less in cohort 4.

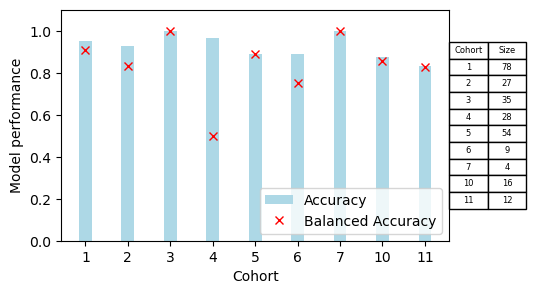

**Figure S4.** Model accuracy (blue bar) and balanced accuracy (across tracer type, red cross) within each parent cohort in the test set, shown alongside their respective sizes.

**S5. Group-averaged saliency maps**

To generate group averaged maps, elastix transformation parameters were obtained by registering each test participant’s T1w MRI scan to the MNI-152 template (n=261, two test participants had missing parameters). To bring the saliency maps into native space, the spatial preprocessing steps used for model training (reorientation, resampling and resizing (crop or pad)) was reversed to ensure that the saliency map dimensions matched each individuals static PET dimensions. Then, the saliency maps were transformed from native space to MNI using the elastix parameters, and averaged. Figure S5a shows the difference in group-averaged saliency maps for amyloid-positive and amyloid-negative participants across all 10 XAI methods. Figure S5b shows the difference in group-averaged saliency maps across the two tracers.

**(a)**

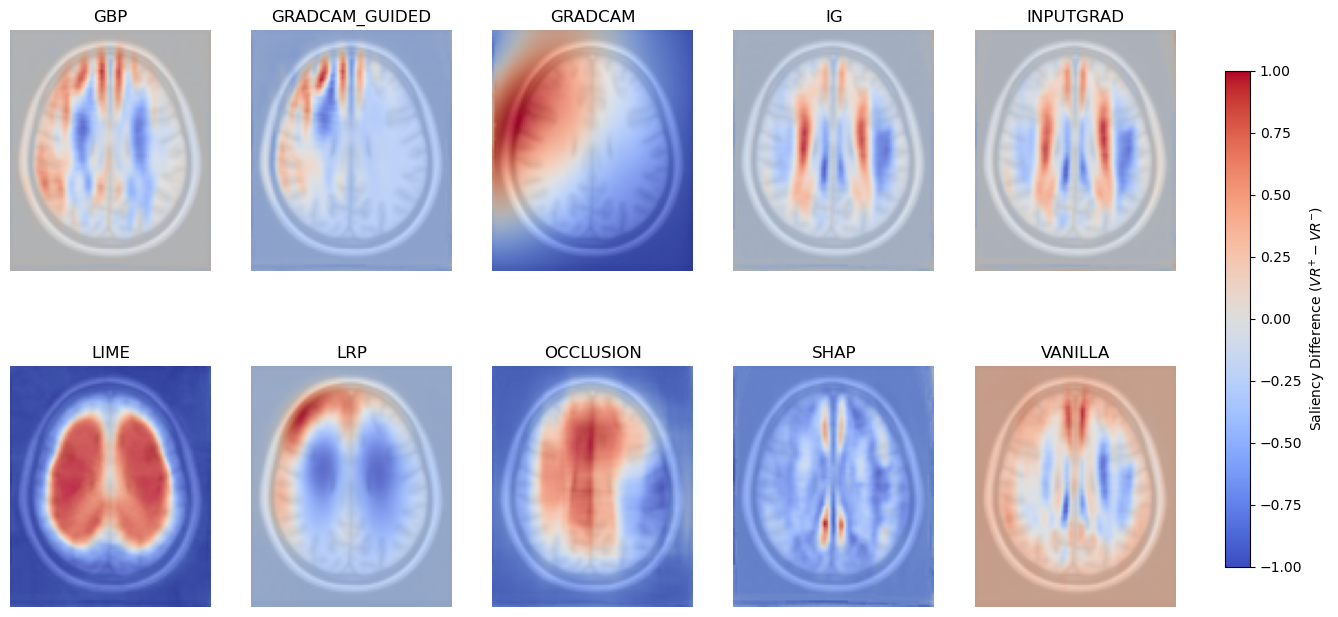

**(b)**

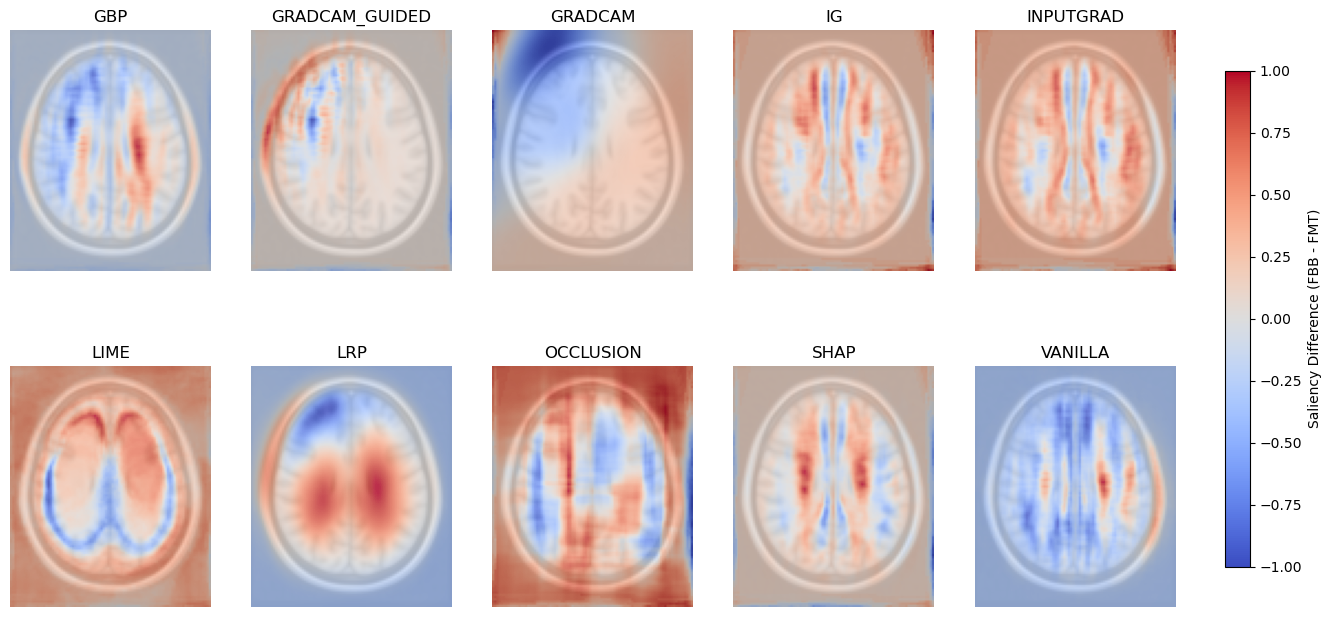

**Figure S5.** Difference map across group-averaged saliency maps between **(a)** visually amyloid-positive (n=59) and visually amyloid-negative (n=202) test participants and **(b)** across the two tracers, FBB (n=105) and FMT (n=256). Abbreviations: BP = Backpropagation, LIME = Local Interpretable Model Explanations, LRP = Layer-wise Relevance Propagation, IG = Integrated Gradients, GC = Grad-CAM.

**S6. Centiloid values for misclassified test participants**

The model misclassified 18 test participants according to the consensus visual read label. Six if the misclassified test participants received the FBB tracer and 12 received FMT. The visual read certainty scores were 5 for 11 participants, 4 for 3 participants, 3 for 1 participant, and the remaining three participants had missing certainty scores. The global cortical average (gca) Centiloid (CL) values are shown in below for 16 of the 18 misclassified participants (values were missing for 2). Five of the misclassified subjects fall within the grey-zone (10-30 CL) based on their gca CL values.

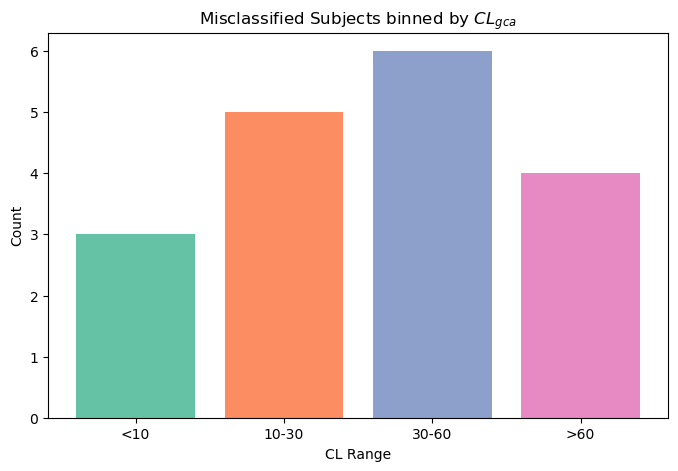

**Figure S6.** Global cortical average (gca) values for 16 test participants that were misclassified according to their consensus visual read labels.

**S7. Visual read certainty and model confidence**

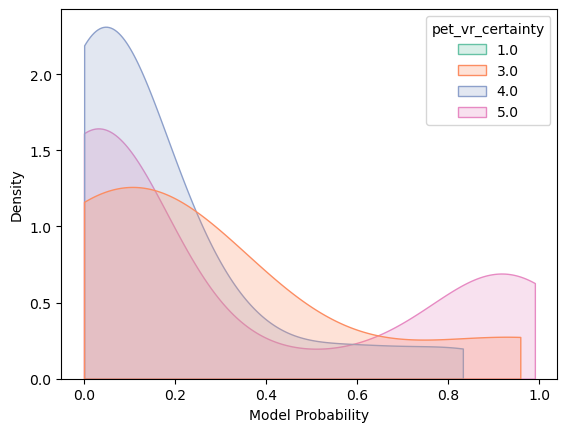

**Figure S7.** KDE plot showing the distribution of model probabilities grouped according to the visual read certainty score (pet_vr_certainty) for all test participants. The distributions are shown using a common norm (y-axis) to aid visualisation (few cases with scores <5).

When visual read certainty is weak (<= 3), the model probability also indicated uncertainty in the prediction with a higher density of values between 0.2 and 0.6 compared to when visual read certainty is stronger (>3). This is a limitation of training on visual read labels, since the errors are propagated to the model during training. This should be taken to account if automated tools are to be used to assist decision-making, since the benefit of an additional rater is less apparent.
